# Modality-specific deficits in thermosensory spatial summation and evidence accumulation in diabetic polyneuropathy

**DOI:** 10.64898/2026.12.09.26370029

**Authors:** Camilla E. Krænge, Jesper Fischer Ehmsen, Alexandra G. Mitchell, Arthur S. Courtin, Peter K. Brask-Thomsen, Sandra S. Gylfadottir, Francesca Fardo

## Abstract

Patients with diabetic polyneuropathy (DPN) have impaired thermal sensation, which increases their risk of thermal injury in daily life. Recognising potentially harmful temperatures depends partly on how thermal signals are integrated across the skin and used in perceptual decisions. Reduced peripheral input may weaken the contribution of spatial summation to perceived intensity and slow the accumulation of evidence needed to identify a thermal stimulus. We examined these effects using psychophysics and drift diffusion modelling in 28 patients with DPN and 37 healthy controls of similar age. Participants maintained forearm contact with a thermode until they identified the stimulus as cold or warm. We varied stimulus intensity and spatial configuration to examine spatial summation and lateral inhibition. Modelling separated sensory evidence accumulation, response caution and non-decision time. Patients with DPN showed reduced spatial summation, expressed differently in intensity ratings and drift rates. For high-intensity heat, increasing stimulus area produced a smaller increase in perceived intensity in patients with DPN than in controls. For low-intensity cold, increasing stimulus area produced a smaller increase in evidence accumulation rate in patients with DPN than in controls. Lateral inhibition and response caution were comparable between groups. These differences occurred with threshold-calibrated intensities, preserved accuracy and no overall group differences in drift rates or ratings. Thus, increasing stimulus area contributed less to perceived heat intensity and to sensory evidence supporting cold identification in patients with DPN than in controls, supporting assessment of spatial integration as a component of thermosensory function.

**Significance statement:** The functional consequences of DPN depend on both the loss of sensory input and the processing of residual signals. Assessing spatial integration and perceptual decision-making can help clarify the relationship between peripheral nerve damage and thermosensory dysfunction.

## Introduction

Diabetic polyneuropathy (DPN) is a prevalent complication of diabetes, characterised by damage to peripheral somatosensory nerves. It can produce both diminished thermal sensitivity and hypersensitivity, ^1;2^ while loss of protective sensation contributes to unnoticed injuries. Although nerve conduction studies can document peripheral nerve dysfunction, changes in thermal detection thresholds alone cannot establish how much of the perceptual change is attributable to altered peripheral input. ^3;4^ Central processing could also contribute, as DPN is associated with cortical thinning ^5;6^ and altered resting-state connectivity. ^7^ Changes in the signals carried by peripheral nerves and in how the brain processes those signals could influence how patients with DPN integrate thermal information across the skin and use it to make perceptual decisions.

Spatial integration concerns how sensory signals from different skin locations combine to shape perception. Peripheral nerve fibre loss could alter this process by changing the input available for integration. Two relevant processes are spatial summation and lateral inhibition. Spatial summation occurs when stimulating a larger skin area increases perceived intensity, ^8;9^ whereas lateral inhibition occurs when active neurons suppress neighbouring neurons. The perceptual effects of lateral inhibition can be examined by comparing stimulation of adjacent and separated sites while keeping the total stimulated area constant. Greater perceived intensity at separated sites is interpreted as evidence of reduced inhibition between spatially distant inputs. ^10;11^ In healthy adults, we previously found that spatial summation of cold was selectively reduced with ageing, while lateral inhibition was preserved. ^12^ Whether these spatial processes also differ in their vulnerability to DPN remains unknown. The information obtained from thermal stimulation must also support perceptual decisions. Identifying a stimulus as cold or warm depends on the sensory evidence available and the amount of evidence a person requires before reaching a perceptual decision. Detection thresholds establish when a temperature change becomes perceptible, but do not distinguish these contributions. The drift diffusion model (DDM) separates evidence accumulation from response caution and non-decisional processes, including stimulus encoding and response execution. ^13;14^ Although widely used in cognitive psychology, ^14;15^ its applications in pain research remain limited. ^16;17^ We recently showed that healthy ageing selectively reduces evidence accumulation rates for cold stimuli while increasing response caution. ^12^ In patients with DPN, this approach can help determine whether altered thermal input affects the evidence supporting a perceptual decision and whether people adjust their response caution.

Here, we examined thermosensory judgements in individuals with DPN and controls using stimuli that varied in modality (cold vs. warm), intensity and spatial configuration. Because stimulus intensities were calibrated to each participant’s own detection and pain thresholds, the design equates detectability across groups, so that group differences index how suprathreshold thermal input is pooled across the skin and used for decisions. We combined subjective intensity ratings with DDM analysis of choice accuracy and response time to examine how spatial summation and lateral inhibition are expressed in perceived intensity and evidence accumulation. We hypothesised that compromised peripheral input in patients with DPN would reduce drift rates and examined whether this reduction depended on stimulus modality, intensity and spatial configuration.

## Methods

### Participants

A total of 34 individuals with a probable diagnosis of diabetic polyneuropathy (DPN) were enrolled in the study. Probable neuropathy was determined according to the Toronto Consensus Grading Scale, ^18^ and patients were recruited from the Danish Centre for Strategic Research in Type 2 Diabetes (DD2) cohort. ^19–22^ Probable DPN required two or more of the following: neuropathic symptoms, decreased distal sensation, or decreased or absent ankle reflexes, assessed by structured interview and bedside neurological examination. Before data analysis, data from five participants were excluded because they did not complete 70% of the task trials. After initial analyses, one further patient was excluded because they reported all cold stimuli as warm (0% correct), indicating that the cold–warm task could not be performed. The final patient sample consisted of 28 individuals with DPN (13 females, mean (SD) age = 68.4 (9.8) years, range = 47–79).

The healthy control group was drawn from a larger cohort of 70 adults aged 20–80 years who completed the same testing protocol. For the present analyses, only individuals aged 47 years or older were included to ensure age compatibility with the patient group across thermosensory tasks. ^12;23^ This yielded a final control sample of 37 healthy adults (20 females, mean (SD) age = 64.2 (9.1) years, range = 47–80).

For both groups, inclusion criteria required participants to be between 20 and 80 years of age and fluent in Danish and/or English. General exclusion criteria included any known neurological disorder other than DPN in the patient group, any psychiatric disorder, pregnancy or lactation, recent jet lag or sleep deprivation, non-diabetes-related dermatological conditions (e.g., eczema or psoriasis), a history of alcohol or drug abuse, cannabis use within the previous four weeks, or alcohol consumption within the previous 48 hours. Healthy individuals were additionally required to have no symptoms or history of neuropathy or chronic pain and to self-identify as physically healthy.

The experiment took place at Aarhus University Hospital, Aarhus, Denmark, and was approved by the Region Midtjylland Ethics Committee (case no. 1-10-72-168-23) and adhered to the current version of the Declaration of Helsinki (2013). Participants provided written informed consent prior to their participation in the study and were compensated for their participation.

### Procedure

Participants completed a set of questionnaires followed by three thermosensory tasks. The first task measured cold detection, warm detection, cold pain, and heat pain thresholds using an adaptive Bayesian staircase procedure, Psi. ^24^ On each trial, the stimulus intensity was determined by the participant’s previous response, enabling efficient sampling of temperature values that were most informative for identifying the point at which a sensation was first detected or when a distinct pain quality emerged (e.g., burning, stinging, aching). The thresholding task was always administered first because the resulting individualized temperatures served as inputs to the two subsequent thermosensory decision-making tasks examining paradoxical heat sensation and spatial integration. These two tasks were counterbalanced across participants using an AB/BA design. Detailed descriptions of the thresholding procedure can be found in Courtin et al., ^23^ with task-specific details for paradoxical heat sensation reported in Ehmsen et al. ^25^ and comparable methodological information for spatial integration provided in Krænge et al. ^12^ The present study focuses specifically on spatial integration in thermosensory decision-making in individuals with neuropathy and healthy controls of similar age.

### Task

In each trial of the thermosensory decision-making task, the thermode was heated or cooled from its 30°C baseline to the participant’s individualized target temperature while the arm was kept off the device (Fig. 1D). Once the target temperature was reached, participants placed their dominant forearm on the thermode and kept it there until they had decided whether the stimulus felt cold or warm. The duration of this contact, recorded via a force-sensing resistor, served as the main outcome measure reflecting the period of thermosensory evidence accumulation necessary to reach a decision. After removing the arm, participants indicated whether the stimulus had been cold or warm by pressing the corresponding left or right arrow key with the same hand. This keypress reflected the choice that had already been made before the arm was lifted. Following the categorical decision, participants provided two continuous ratings: the perceived intensity of the thermal sensation (cold or warm intensity rating) and the extent to which the stimulus evoked a burning quality (burning rating). Each rating was given on a visual analogue scale ranging from “not at all” to “extremely.” Both the contact period and the rating windows were limited to 10 s, and trials exceeding this limit were repeated up to three times. Only the last trial repetition was included in the analyses.

**Figure 1.**
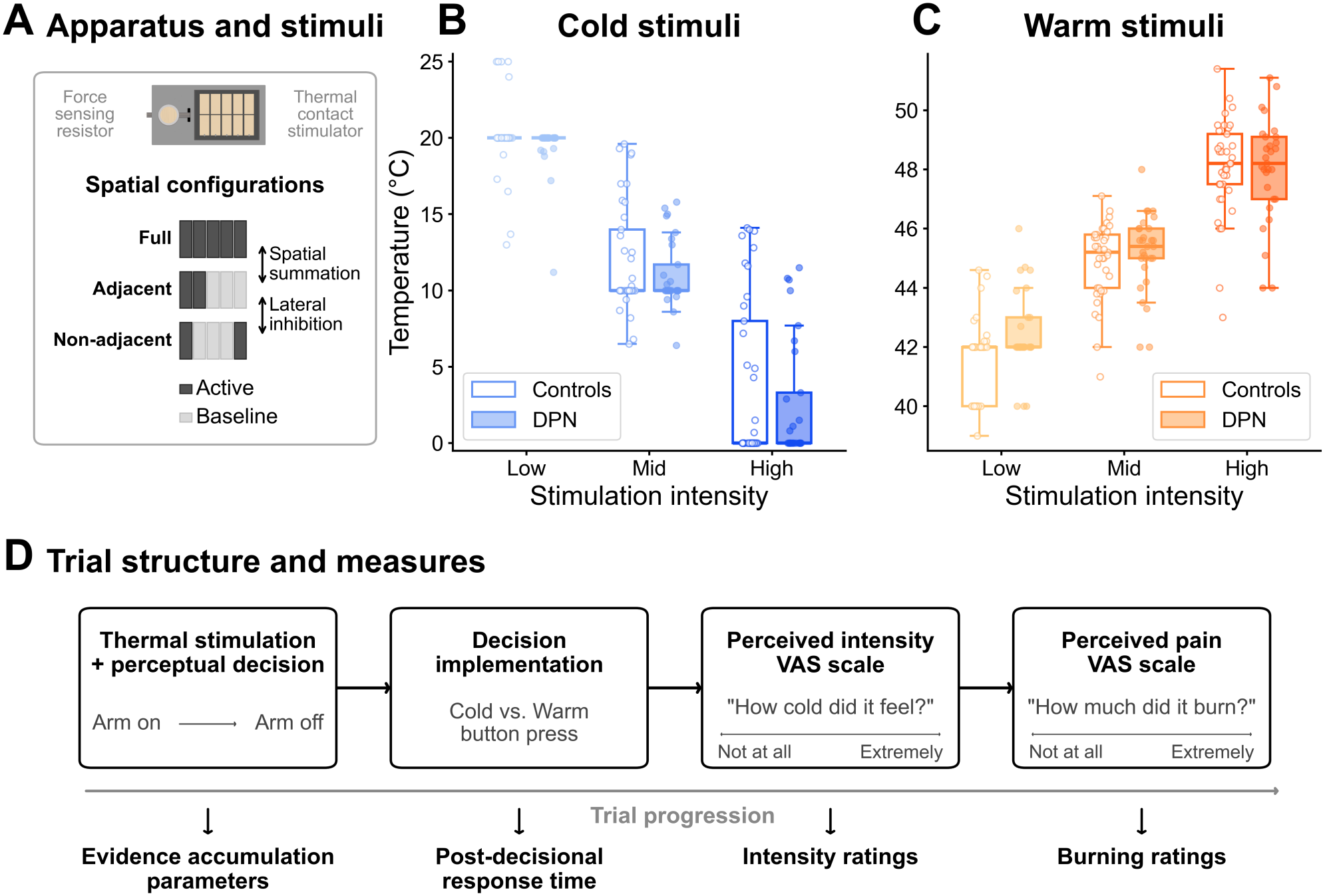
Experimental design. (A) Apparatus and stimuli. Top: the thermal contact stimulator (T11 QST thermode array) with five independently controlled Peltier elements and an integrated force sensing resistor. Bottom: spatial configurations used in the experiment. In the Full configuration, all five elements were active; in the Adjacent configuration, two neighbouring elements were active; in the Non-adjacent configuration, two separated elements were active. The remaining elements delivered a baseline temperature (30 °C). Spatial summation was operationalised as the difference between the Full and Adjacent configurations, and lateral inhibition as the difference between the Adjacent and Non-adjacent configurations. (B) Calibrated cold stimulation temperatures for controls (open symbols, white fill) and patients with diabetic polyneuropathy (DPN; filled symbols, tinted fill) across three individually calibrated intensity levels (Low, Mid, High). (C) Calibrated warm stimulation temperatures, plotted as in (B). (D) Trial structure and measures. Each trial consisted of four phases: (1) thermal stimulation combined with a perceptual decision (i.e., moving the arm away to terminate contact with the thermode because a decision was reached), yielding evidence accumulation parameters; (2) decision implementation via button press (cold vs. warm), yielding post-decisional response time; (3) perceived intensity rating on a visual analogue scale (VAS); and (4) perceived burning rating on a VAS.

Participants first completed 10 practice trials to familiarize themselves with the task, followed by 360 experimental trials. They were instructed to make their best guess about the thermosensory modality if they were uncertain. To minimize carry-over effects such as habituation or sensitization, participants were prompted via on-screen instructions to alternate the forearm contact point between two predefined locations every five trials and after each high-intensity stimulus. A scheduled break was provided after every 100 trials, resulting in three breaks across the session.

### Response-time acquisition via force-sensing resistor system

The duration of arm contact with the thermode was quantified using a force-sensitive setup positioned beneath the thermode. A force-sensing resistor (FSR-402; Interlink Electronics) was mounted inside a custom 3D-printed frame that held it in fixed alignment with the stimulation surface. The sensor registered changes in pressure when the participant’s arm made contact with the thermode and when it was later removed. The FSR was connected in series with a 100 kΩ resistor and interfaced with an Arduino Uno microcontroller, which sampled the sensor output continuously using a custom C++ script and streamed the values to a computer. To ensure safe operation and avoid excess heat accumulation around the sensor, the housing incorporated ventilation features and an external fan, which was active throughout the experiment.

### Stimulation

All thermal stimulation was delivered using the T11 Thermal Contact Stimulator (QST.Lab, Strasbourg, France), which consists of five separately controlled thermal elements arranged in a single contact array (total surface area 900 mm^2^; individual elements 7.4 *×*24.2 mm; Fig. 1A). For both cold and warm modalities, stimuli were presented at three distinct intensities (low, mid, high) and across three different spatial configurations (adjacent, non-adjacent, full). Each stimulus combination was repeated 20 times, for a total of 360 trials. The trial order was pseudorandomized such that all conditions were presented once before any condition could reoccur.

### Stimulus intensities

We selected three stimulus intensities for each thermal modality based on each participant’s individual psychometric function. Two anchor points were used: the temperature associated with a 50% probability of detecting a thermal change (i.e., cold and warm detection thresholds) and the temperature associated with a 50% probability of reporting pain (i.e., cold and heat pain thresholds). From these anchors, we derived low- and high-intensity values using the slope of the participant’s psychometric function. The low-intensity temperatures were defined as the detection threshold decreased (for cold stimuli) or increased (for warm stimuli) by three times the inverse of the slope, ensuring that this stimulus was consistently detectable. Conversely, the high-intensity temperatures were obtained by subtracting (cold) or adding (warm) two times the inverse of the slope to the pain threshold, corresponding to the maximum intensity consistently not eliciting pain sensations. A medium-intensity temperature was then positioned midway between the low and high levels.

To maintain a clear perceptual separation between intensities, we required a minimum difference of 6 °C between low and high intensities for cold stimuli and 4 °C for warm stimuli. In addition, low-intensity temperatures were constrained to be below 20 °C for cold stimuli and above 42 °C for warm stimuli. However, if both the minimum-distance constraint and these lower bounds could not be met, the lowest intensities were adjusted to 25 °C (cold) or 38 °C (warm). This procedure resulted in well-separated intensities that were comparable across the two participant groups (Table 1; Fig. 1B, C). Because intensities were anchored to individual thresholds, group comparisons were made at matched detectability rather than at matched physical temperature.

**Table 1.** Stimulation temperatures and task accuracy per modality and intensity across groups.

|  |  | Temperature |  | Accuracy |  |
| Modality | Intensity | DPN | Controls | DPN | Controls |
|---|---|---|---|---|---|
| Cold | Low | 19.5 ± 1.7°C | 20.1 ± 2.5°C | 89.5 ± 12.0% | 81.3 ± 13.3% |
|  | Mid | 11.0 ± 2.2°C | 12.0 ± 3.6°C | 92.2 ± 9.5% | 90.0 ± 13.7% |
|  | High | 2.6 ± 4.0°C | 3.8 ± 5.3°C | 93.6 ± 8.2% | 90.4 ± 13.3% |
| Warm | Low | 42.4 ± 1.4°C | 41.6 ± 1.3°C | 90.2 ± 10.7% | 95.4 ± 5.0% |
|  | Mid | 45.2 ± 1.3°C | 44.9 ± 1.3°C | 93.7 ± 6.1% | 96.4 ± 4.8% |
|  | High | 48.0 ± 1.8°C | 48.1 ± 1.6°C | 97.3 ± 3.8% | 97.9 ± 4.2% |

*Note.* Each cell reports the mean value ± standard deviation across participants.

### Stimulus configurations

Three stimulation configurations were used to examine spatial integration in thermosensation (Fig. 1A). Spatial summation was assessed by comparing stimulation of two adjacent active zones (with the remaining three zones at baseline) to stimulation of all five zones simultaneously. Lateral inhibition was evaluated by contrasting two adjacent active zones with two non-adjacent zones. The adjacent pair was randomly selected from the four possible neighboring pairs, whereas the non-adjacent configuration always involved activating the two outermost zones, aligning their positions with the boundaries of the full configuration.

***Questionnaire analyses***

Participants completed self-report questionnaires assessing neuropathy symptoms (Michigan Neuropathy Screening Instrument [MNSI] ^26^), neuropathic pain screening (Douleur Neuropathique 4 [DN4] ^27^; DPN group only), neuropathic pain phenotype (Neuropathic Pain Symptom Inventory [NPSI] ^28^; DPN group only), depression (Patient Health Questionnaire-9 [PHQ-9] ^29^), and anxiety (State-Trait Inventory for Cognitive and Somatic Anxiety [STICSA] ^30^). Standard sum scores were computed for MNSI (13 scored items; range 0–13), PHQ-9 (9 items; range 0–27), and STICSA (state and trait subscales; 21 items each; range 21–84). NPSI scores were computed for five subscales: burning, pressing/deep, paroxysmal, evoked, and paraesthesia/dysaesthesia (see Supplementary Material S1 for scoring details). Bayesian group comparisons (DPN vs. HC) were conducted for MNSI, PHQ-9, and STICSA scores. Bayesian correlations were computed between questionnaire scores and subject-level DDM parameter estimates (drift rate, boundary separation, non-decision time) to test whether neuropathy severity or psychological symptoms were associated with individual differences in evidence accumulation (see Supplementary Material S1, Tables S1-S4).

### Modelling analyses

Within a Bayesian framework, we modelled three components of thermosensory decision-making: subjective perception, evidence accumulation, and post-decision processes (Table S5).

Intensity and burning ratings were analysed using ordered beta regression models, which are appropriate for continuous outcomes constrained within two fixed bounds.

Decision formation was examined using a hierarchical drift–diffusion model (DDM) applied to cold–warm choices and decision time (thermode-contact duration). The DDM provided estimates of drift rate, decision boundary, and non-decision time, while the starting-point bias was fixed at 0.5 (i.e., no a priori bias toward either response). Before fitting, each participant’s three fastest trials per modality were removed. The DDM provides estimates of latent processes (Fig. 2): drift rate (v) reflects the efficiency of sensory evidence accumulation, the decision boundary (a) reflects response caution, and the non-decision time (t) component reflects processes unrelated to evidence accumulation such as afferent conduction and motor execution. Non-decision time was parameterised on the logit scale as a proportion of the interval between 0.1 s and each participant’s fastest response for that modality; for interpretation, we also converted it to seconds for each participant and posterior draw.

**Figure 2.**
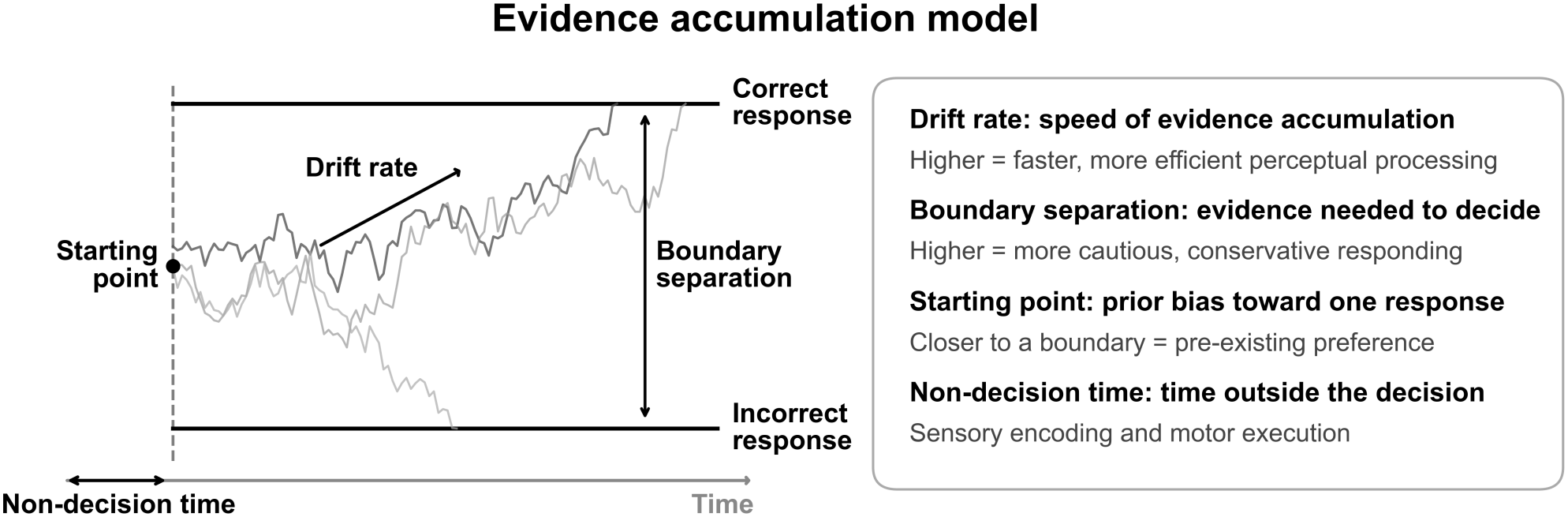
Evidence accumulation model. Left: schematic of the drift diffusion model (DDM). After the non-decision time, noisy sensory evidence accumulates from the starting point until it reaches either the correct or the incorrect response boundary. Right: interpretation of the four parameters: drift rate (speed of evidence accumulation), boundary separation (amount of evidence required before committing to a decision), starting point (prior bias toward one response; fixed at half the boundary separation in the present model), and non-decision time (time for sensory encoding and motor execution).

Post-decision response time, defined as the interval between removing the arm from the thermode and pressing the response key, was analysed using a separate Bayesian model with a shifted lognormal likelihood. This measure reflects motor execution time and may also index confidence in the decision already made.

All models tested how spatial integration influenced behaviour by comparing configurations that differed in stimulated area (full vs. adjacent) and distance (non-adjacent vs. adjacent), corresponding to spatial summation and lateral inhibition. Interactions between spatial configuration, modality, intensity, and group (DPN vs. controls) were included using predefined contrast codings (Table S6). Overall group differences were assessed by averaging the model-predicted difference between groups over all stimulus conditions.

### Model estimation and statistical inference

All analyses were implemented in Stan, ^31^ with data visualization performed in R. ^32^ All models were estimated using four independent chains, each with 2,000 warm-up iterations followed by 2,000 sampling iterations, resulting in a total of 8,000 post-warm-up samples for inference. Model convergence was assessed using an R-hat threshold of 1.01 and an effective sample size (ESS) cutoff of 400. We also monitored divergent transitions and visually inspected trace plots to evaluate sampling quality. No divergent transitions occurred in any model; group-level parameters had R-hat values *≤*1.01, except for one who had a value slightly over the cut off (out of 161 parameters; i.e., 0.6%; a boundary-separation group mean in the drift diffusion model, R-hat = 1.014), and bulk effective sample sizes *≥*453. The target average acceptance probability was set to 0.99, and the maximum tree depth was set to 15 for the ordered beta regression and shifted lognormal models and to 12 for the drift diffusion model. Model fit was assessed with posterior predictive checks (Supplementary Material S3).

For all models, we assessed whether predictor effects are statistically meaningful by computing the proportion of posterior samples above and below zero. An effect was considered significant if either proportion is below .025, equivalent to a two-sided test with *α* = .05. For interpretability, we will report pseudo p-values (P), calculated as:

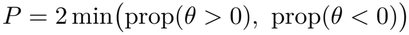

where *prop*(*θ >* 0) is the proportion of posterior draws greater than zero, and *prop*(*θ <* 0) is the proportion less than zero. These pseudo-p-values can be interpreted like classical p-values (i.e., *P* < .05 indicates significance).

## Results

### Stimulus temperatures and task performance

Individualized stimulation temperatures are summarised in Table 1. Cold stimuli ranged from approximately 20°C (low intensity) to 3–4°C (high intensity), and warm stimuli from approximately 42°C (low intensity) to 48°C (high intensity), with comparable temperatures across groups. Overall response accuracy was high in both groups, with DPN patients correctly identifying 91.8% of cold and 93.7% of warm stimuli, and healthy controls correctly identifying 87.2% of cold and 96.6% of warm stimuli. Accuracy increased with stimulus intensity in both groups (Table 1). Median contact times were shorter in DPN patients (cold: 2.36 s; warm: 2.14 s) than in healthy controls (cold: 2.57 s; warm: 2.54 s). Averaged over all stimulus conditions, DPN patients did not credibly differ from healthy controls in drift rate (difference = -0.10, 95% HDI [-0.28, 0.06], p = .21; cold: -0.06, 95% HDI [-0.27, 0.15], p = .58; warm: -0.15, 95% HDI [-0.32, 0.02], p = .08), intensity ratings (-0.8 points on the 0–100 scale, 95% HDI [-9.4, 8.3]) or burning ratings (-0.5 points, 95% HDI [-7.3, 6.6]). Group effects were therefore confined to how these measures changed with the spatial configuration of stimulation.

### Spatial summation effects

#### Intensity ratings

Spatial summation, defined as the difference between the Full and Adjacent stimulus configurations, significantly enhanced subjective intensity ratings (area main effect: *β* = 0.54, 95% HDI [0.49, 0.60], p < .001; Fig. 3A). This corresponds to an average increase of 8.8 points (95% HDI [7.1, 10.7]) on the 0–100 rating scale. However, this effect varied with thermal modality, stimulation intensity and patient status.

**Figure 3.**
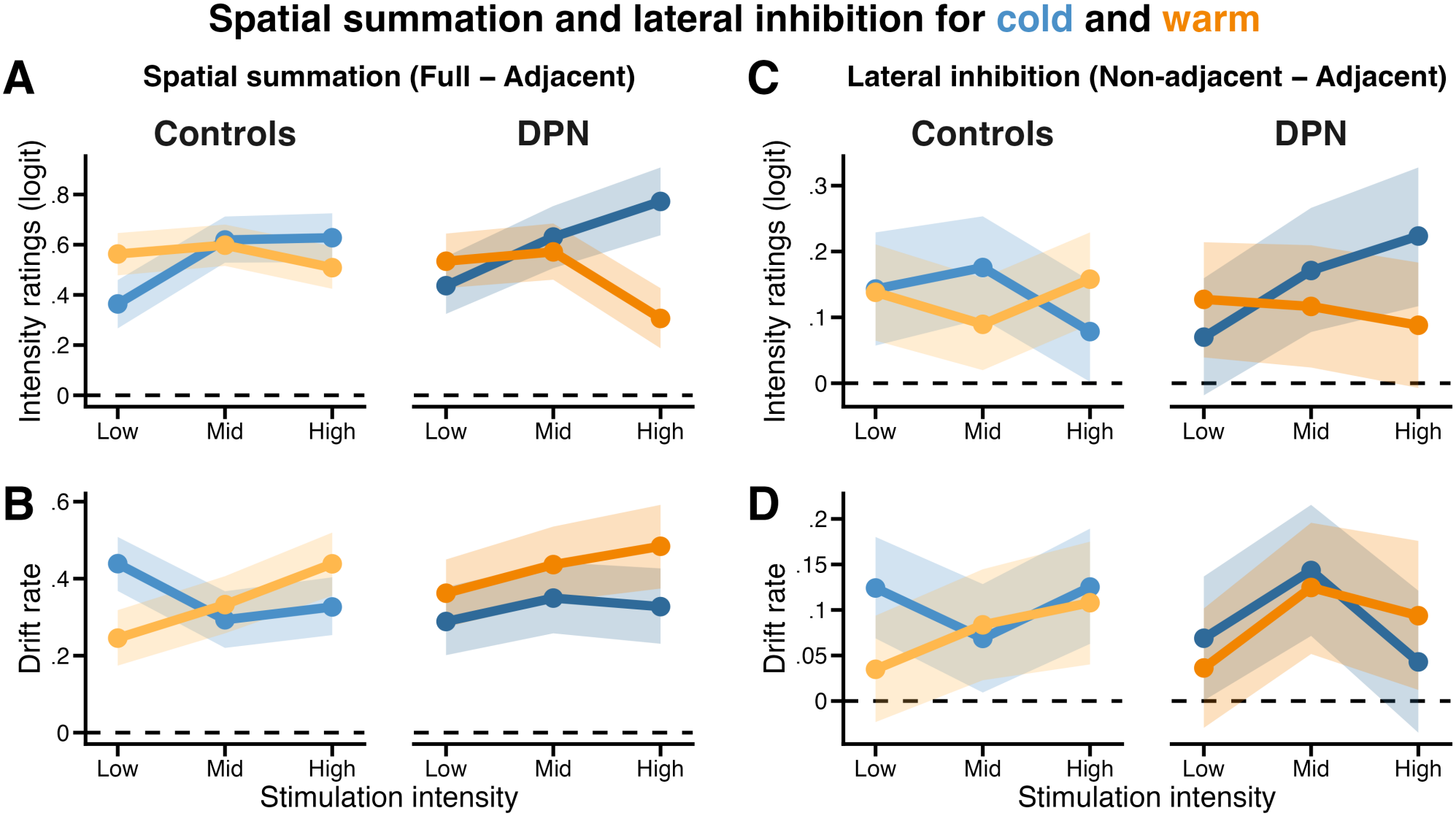
Spatial summation and lateral inhibition effects across group, modality, and stimulus intensity. Spatial summation (A, B) was quantified as the difference between the Full (five-bar) and Adjacent (two-bar) stimulation configurations, and lateral inhibition (C, D) as the difference between the Non-adjacent (two-bar, separated) and Adjacent (two-bar, contiguous) configurations, across three stimulus intensities (Low, Mid, High) and two thermal modalities (Cold = blue; Warm = orange; darker shades for DPN patients). Results are shown separately for healthy controls (left) and DPN patients (right) within each panel. Panels show effects on intensity ratings (A, C) and drift rates from the drift diffusion model (B, D); effects on burning ratings and post-decisional response times are shown in Supplementary Figures S4 and S5. Lines connect group means across intensity levels; shaded ribbons indicate 90% credible intervals. Intensity ratings are expressed on the logit scale (A, C) and drift rates in raw units (B, D). Positive values indicate that larger stimulation areas (spatial summation) or greater separation between stimulated areas (lateral inhibition) are associated with higher intensity ratings or faster evidence accumulation. The dashed horizontal line marks zero (no effect).

A significant four-way interaction (area *×*modality *×*intensity2*×* status: *β* = -0.31, 95% HDI [-0.57, -0.05], p = .019) indicated that group differences in spatial summation were modality-specific at high intensities. Follow-up analyses showed that in DPN patients, spatial summation decreased with increasing warm intensity (area*×* intensity2: *β* = -0.27, 95% HDI [-0.41, -0.12], p = .002) but not cold intensity, whereas neither modality showed this pattern in healthy controls. The only significant group difference was for the highest heat intensity, where DPN patients showed reduced spatial summation compared to healthy controls (*β* = -0.20, 95% HDI [-0.37, -0.02], p = .03; all other ps*≥* .14).

In summary, spatial summation consistently increased perceived intensity, but DPN patients showed selectively reduced spatial summation for high-intensity heat stimulation.

#### Burning ratings

Burning ratings paralleled intensity ratings, but without group differences (Fig. S4A). Spatial summation enhanced burning ratings (area main effect: *β* = 0.51, 95% HDI [0.44, 0.57], p < .001; an average increase of 5.2 points, 95% HDI [3.6, 6.8], on the 0–100 scale) and, in both groups, decreased from medium to high warm intensity (area *×* intensity2: healthy controls *β* = *−*0.27, 95% HDI [*−* 0.42, *−* 0.13], p < .001; DPN patients *β* = *−* 0.34, 95% HDI [*−* 0.50, *−*0.15], p < .001), with no corresponding change for cold stimuli. Neither four-way interaction with group status was significant (ps*≥*.11).

#### Drift rates

Spatial summation significantly increased drift rates across all conditions (area main effect: *β* = 0.36, 95% HDI [0.32, 0.41], p < .001; Fig. 3B), indicating that larger stimulated areas were associated with faster accumulation of sensory evidence.

A significant four-way interaction (area *×*modality *×* intensity1 *×*status: *β* = -0.22, 95% HDI [-0.44, -0.01], p = .04) indicated that group differences were modality-specific at low intensities. Follow-up analyses showed that in healthy controls, spatial summation decreased with increasing cold intensity (area *×* intensity1: *β* = -0.15, 95% HDI [-0.24, -0.05], p = .002), whereas no such modulation was observed in DPN patients. The only significant group difference was for low-intensity cold stimulation, where spatial summation was stronger in healthy controls than in DPN patients (*β* = -0.15, 95% HDI [-0.29, -0.02], p = .02; all other ps > .09).

Patients with DPN therefore had reduced spatial summation for different stimuli depending on the measure: for high-intensity heat in subjective ratings, and for low-intensity cold in the rate of evidence accumulation. This dissociation points to distinct effects of neuropathy on sensory evidence accumulation for cold detection versus perceived intensity of heat stimulation. A direct comparison of the two measures on a common relative scale supported this crossover (difference between the measure *×* group contrasts at low-intensity cold and high-intensity warm: *−*1.05, 95% HDI [ *−*1.77, *−*0.36], p = .002; exploratory, Supplementary Material S5).

#### Post-decisional response times

Spatial summation did not affect post-decisional response times (area main effect: *β* = *−*0.01, 95% HDI [ *−*0.02, 0.01], p = .31; Fig. S4B), and none of its interactions with modality, intensity or group status, nor any group comparison, was significant (all ps *≥* .27).

### Lateral inhibition effects vary with intensity and thermal modality

#### Intensity ratings

Lateral inhibition, reflected in higher perceived intensity for non-adjacent compared to adjacent stimulation, was significant across conditions (distance main effect: *β* = 0.13, 95% HDI [0.10, 0.16], p < .001; Fig. 3C), corresponding to an average increase of 1.9 points (95% HDI [1.3, 2.6]) on the 0– 100 rating scale. This effect varied with stimulation intensity and thermal modality.

No significant four-way interactions between distance, modality, intensity, and status were found (ps *≥*.053). Within healthy controls, there was a marginal modality-dependent modulation at high intensities (distance *×* modality *×* intensity2: p = .048), but this did not decompose further, and no pairwise group differences reached significance (ps > .06). Lateral inhibition in intensity ratings was thus present in both groups without strong group differences.

##### Burning ratings

Non-adjacent stimulation also increased burning ratings (distance main effect: *β* = 0.10, 95% HDI [0.05, 0.15], p < .001; Fig. S5A), with no significant interactions with status, intensity or modality.

##### Drift rates

Lateral inhibition significantly increased drift rates on average across conditions (distance main effect: *β* = 0.09, 95% HDI [0.06, 0.11], p < .001; Fig. 3D), indicating that larger distances between stimulated areas were associated with faster accumulation of sensory evidence. No higher-level interactions were significant.

##### Post-decisional response times

Lateral inhibition did not, on average, affect post-decisional response times (distance main effect: *β* = 0.00, 95% HDI [*−* 0.02, 0.01], p = .50; Fig. S5B). A borderline four-way interaction from medium to high intensity (distance*×* modality*×* intensity2*×* status: *β* = 0.13, 95% HDI [ *−*0.00, 0.25], p = .04), reflecting a small increase for high-intensity warm stimuli in DPN patients, was not supported by the within-group or group contrasts (ps > .09).

### Decision boundary and non-decision time

Beyond drift rates, we examined two additional DDM parameters: boundary separation, which reflects response caution, and non-decision time, which reflects processes unrelated to evidence accumulation such as sensory encoding and motor execution. Boundary separation did not differ between DPN patients and healthy controls (*β* = -0.03, 95% HDI [-0.17, 0.12], p = .71), indicating comparable decision caution across groups.

Non-decision time showed a significant modality effect in healthy controls, with longer non-decision times for warm compared to cold stimuli (logit scale, *β* = 0.56, 95% HDI [0.12, 0.98], p = .01). Critically, this modality difference was modulated by group status (status*×* modality: *β* = -0.91, 95% HDI [-1.78, -0.09], p = .04), such that the normal pattern of longer warm than cold non-decision times was abolished in DPN patients.

## Discussion

This study investigated how diabetic polyneuropathy affects the spatial integration of thermosensory signals and the decision processes that act on them. We identified selective and modality-specific reductions in spatial summation in patients with DPN that differed depending on the level of processing examined. Because intensities were matched to each participant’s thresholds, and DPN patients identified stimuli as accurately as controls and did not differ from them in overall drift rates or ratings, these effects concern how suprathreshold input is integrated across the skin rather than reduced detectability. Lateral inhibition and decision caution were comparable between groups, and non-decision time differed in its modality pattern, indicating that thermosensory decision-making in patients with DPN is affected selectively rather than diffusely.

### Modality-specific disruptions of spatial summation

Spatial summation robustly increased both subjective ratings and evidence accumulation rates across conditions, consistent with classical psychophysical findings. ^8;9;33^ The central finding of this study is that patients with DPN showed selectively reduced spatial summation, but the affected modality and intensity range depended on the outcome measure. For subjective intensity ratings, the only significant group difference was reduced spatial summation at the highest heat intensity. For drift rates, the only significant group difference was reduced spatial summation for low-intensity cold stimulation.

This pattern may reflect differences in how spatial integration contributes to stimulus identification and perceived intensity. At high heat intensities, where stimulus identity is readily established, reduced spatial summation may primarily affect perceived magnitude. For weak cold stimuli near detection threshold, spatial integration may contribute more directly to the sensory evidence supporting identification, making its disruption more apparent in drift rates. Ratings and drift rates may therefore reveal different consequences of impaired spatial integration, depending on modality and stimulus intensity.

Reduced spatial summation of high-intensity heat in subjective ratings may reflect the loss of peripheral C-fibre afferents in DPN. ^34;35^ A lower afferent density may limit the additional input recruited as stimulation area increases, reducing the corresponding increase in perceived intensity. The restriction of this deficit to high intensities, at which nociceptive C-fibres are expected to contribute, ^36^ is consistent with the vulnerability of unmyelinated fibres in diabetic small fibre neuropathy. ^2^ Functionally, spatial summation allows perceived heat intensity to increase with the extent of a potentially damaging stimulus. Reduced summation may therefore weaken this perceptual cue to the area exposed to heat, potentially contributing to burn risk even when heat detection is preserved.

Reduced spatial summation of cold in drift rates may similarly reflect afferent loss, but in a different fibre population. Its restriction to low intensities suggests that DPN limits the benefit of spatial integration for stimulus identification when sensory input is weak. Near detection threshold, cold sensation depends primarily on thinly myelinated A*δ*-fibres, which are also affected in DPN. ^23^ Fewer functioning afferents may therefore reduce the additional evidence gained from stimulating a larger area. Healthy ageing shows a similar reduction in cold spatial summation at low intensities, ^12^ although the affected outcome differs: the age-related reduction occurred in subjective ratings, with no corresponding effect on drift rates. In patients with DPN, the reduction in drift rates indicates that impaired spatial integration also affects the sensory evidence supporting cold identification.

In a study involving the same participants, Courtin et al. ^23^ showed that neuropathy affects both the sensitivity (detection thresholds) and precision (psychometric slopes) of cold detection. However, reduced spatial summation of cold evidence was not associated with either measure across participants (Supplementary Material S5, Fig. S6). Together, these results suggest that cold processing in patients with DPN is impaired in both threshold-level detection and the spatial integration of suprathreshold input, with individual differences in detection performance not accounting for the extent of reduced spatial summation.

### No evidence of altered lateral inhibition in patients with DPN

Lateral inhibition was present in both groups for intensity ratings, burning ratings and drift rates, with no significant group differences. This mirrors the pattern observed in healthy ageing ^12^ and is consistent with the inhibitory mechanisms underlying spatial contrast in thermosensation being robust to the type of peripheral nerve damage seen in DPN, although the sample size does not allow small group differences to be ruled out.

### Decision strategy and non-decision time

Boundary separation did not differ between groups, indicating that DPN patients did not adopt a more cautious decision strategy. This contrasts with healthy ageing, where older adults showed elevated boundary separation, consistent with a compensatory adjustment to noisier sensory input. ^12;15;37^ In ageing, degraded sensory representations were accompanied by preserved evidence accumulation and more cautious decisions, whereas in patients with DPN the evidence itself was affected without compensatory caution. One interpretation is that DPN patients may not perceive their sensory deficit as requiring strategic adjustment. This would be consistent with the reduced awareness of sensory loss that characterises DPN and contributes to unnoticed injuries; adding confidence ratings in future studies could test this directly.

In healthy controls, non-decision times were longer for warm than for cold stimuli, consistent with known differences in peripheral conduction speed between thinly myelinated A*δ*-fibres and unmyelinated C-fibres. In DPN patients, this modality difference was abolished, as indicated by a significant interaction between group status and thermal modality. This finding is consistent with altered peripheral fibre function in diabetic small fibre neuropathy.

### Spatial summation across processing levels

Adamczyk et al. ^38^ assessed suprathreshold heat pain on the foot dorsum in patients with polyneuropathy and reported enhanced spatial summation in the painful subgroup, driven primarily by exaggerated pain responses to smaller stimulation areas. Although this direction of effect contrasts with the reduced spatial summation of high-intensity heat found here, methodological differences may account for the discrepancy (e.g., the stimulation site, paradigm differences). In addition, enhanced summation was specific to patients with painful polyneuropathy, whereas our sample was mixed in this respect (DN4 interview score *≥*3 in 15 of 28 patients; Supplementary Table S2). More generally, the sensory profile of individual patients, such as the presence of neuropathic pain or predominantly cold or warm sensory loss, may have influenced how the stimuli were perceived and integrated. Although stimulation temperatures were calibrated to each participant’s own thresholds, larger samples are needed to test whether spatial summation deficits differ between sensory phenotypes.

### Clinical implications

These findings support extending the clinical assessment of DPN beyond detection and pain thresholds. Standard quantitative sensory testing measures thresholds that reflect both sensory and decisional factors, without separating the contributions of evidence accumulation, response caution, and non-decisional processing. ^3;18^ We observed deficits on the forearm, a site relatively spared in length-dependent neuropathy, which typically affects the feet most severely. Spatial summation quantifies the benefit of increasing stimulation area within each participant and may therefore reveal impairments that are not apparent from thresholds. Consistent with this possibility, reduced spatial summation of cold drift rates was not associated with cold detection thresholds within the DPN group. Because spatial summation depends partly on the number of afferents recruited, it may also provide a functional measure of peripheral innervation, a possibility that could be tested by examining its relationship with intraepidermal nerve fibre density. Larger studies are needed to determine whether these measures improve clinical assessment by linking them to neuropathy severity and functional difficulties.

### Limitations and future directions

Several limitations should be noted. The sample size (37 healthy controls, 28 DPN patients) limits statistical power for detecting small interactions or subgroup differences. The cross-sectional design precludes conclusions about whether the observed deficits progress with disease severity. The spatial configurations used here examined one stimulation area and one inter-stimulus distance, limiting the characterisation of spatial tuning of summation and inhibition in patients with DPN. Established measures, such as intraepidermal nerve fibre density, were not available and would help relate the observed functional deficits to specific fibre populations. Stimulation was limited to the forearm; because DPN is length-dependent, effects may be larger at distal sites such as the feet. Finally, the modelling framework assumes fixed decision boundaries within a session and does not account for trial-by-trial adaptations in strategy. Future research should examine whether the modality-specific spatial integration deficits identified here track with disease progression and with independent measures of small fibre function.

### Conclusions

Using psychophysics and drift diffusion modelling, we show that patients with DPN have selectively impaired spatial summation of thermal signals in a modality- and intensity-dependent manner, while we found no evidence of altered lateral inhibition or decision strategy. The pattern of deficits differs across processing levels: subjective ratings are most affected for high-intensity warm stimulation, whereas evidence accumulation is impaired for low-intensity cold stimulation. These dissociations indicate that DPN does not produce a uniform degradation of thermosensory processing but instead disrupts specific aspects of spatial integration that depend on the modality, intensity, and processing stage examined. Together, these findings show that peripheral nerve damage alters how the nervous system pools and evaluates thermal input across space, with potential implications for avoiding thermal injury and detecting small-fibre dysfunction.

## Data Availability

Anonymised trial-level data and analysis code will be made publicly available upon publication. Model fits are available at https://osf.io/cw7y6.

## Declarations

### Funding

This work was supported by a European Research Council Starting Grant (ERC-2020-StG-948838) and a Lundbeck Foundation Experiment Grant (R436-2023-991) to FF.

### Conflicts of interest

The authors declare no conflicts of interest.

### Author contributions (CRediT)

Conceptualization: CEK, JFE, ASC, FF. Data curation: CEK, JFE, AGM. Formal analysis: CEK, JFE, ASC, FF. Investigation: CEK, AGM. Methodology: CEK, JFE, ASC, FF. Resources: PKBT, SSG. Software: CEK, JFE, ASC, FF. Supervision: FF. Funding acquisition: FF. Writing – original draft: CEK, JFE, FF. Writing – review & editing: all authors.

## Acknowledgements

We would like to thank Johanne Sejrskild Rejsenhus for her help with data collection. We also thank all participants, including those recruited from the Danish Centre for Strategic Research in Type 2 Diabetes (DD2) cohort. During manuscript preparation, the authors used large language models for coding assistance (Claude Opus 5.5, Anthropic) and English language editing (GPT-6 Astra).

## Notes

### Competing Interest Statement

The authors have declared no competing interest.

### Author Declarations

The Committees on Health Research Ethics for the Central Denmark Region (De Videnskabsetiske Komiteer for Region Midtjylland) gave ethical approval for this work (case no. 1-10-72-168-23).

