## Supplementary Material for "Modality-specific deficits in thermosensory spatial summation and evidence accumulation in diabetic polyneuropathy"


### S1. Questionnaires

#### *Scoring*

MNSI, PHQ-9 and STICSA were completed by all participants; DN4 and NPSI by the DPN group only. The Pain Sensitivity Questionnaire (PSQ[1]) was also administered but is not reported.

**MNSI.**[2] 15 yes/no items; items 4 and 10 excluded and items 7 and 13 reverse-scored; range 0–13.

**DN4.**[3] Seven yes/no interview items; range 0–7; a score $\geq 3$ suggests neuropathic pain. Used as a sample descriptor: all patients had a clinical diagnosis of diabetic polyneuropathy.

**NPSI.**[4] Five subscales scored 0–10: burning (item 1), pressing/deep (items 2–3), paroxysmal (items 5–6), evoked (items 8–10) and paraesthesia/dysaesthesia (items 11–12). Total intensity is the sum of the 10 intensity items (0–100); frequency items 4 and 7 were not scored.

**PHQ-9.**[5] Nine items scored 0–3; range 0–27. The functional-difficulty item was not scored.

**STICSA.**[6] State and trait subscales of 21 items each, scored 1–4; range 21–84 per subscale.

#### *Descriptive statistics*

**Table S1. Questionnaire scores by group.**

| Group | N | MNSI<br>M (SD) | PHQ-9<br>M (SD) | STICSA State<br>M (SD) | STICSA Trait<br>M (SD) |
|---|---|---|---|---|---|
| DPN | 28 | 5.3 (2.8) | 4.9 (5.3) | 30.1 (8.6) | 29.1 (8.3) |
| HC | 37 | 1.4 (1.2) | 1.7 (1.8) | 24.5 (3.4) | 24.4 (3.2) |

**Table S2. DN4 and NPSI scores for the DPN group.**

| Measure | M (SD) | Range |
|---|---|---|
| DN4 Total (53.6% $\geq 3$) | 2.8 (2.0) | 0–7 |
| Burning (superficial spontaneous) | 3.4 (3.3) | 0.0–9.0 |
| Pressing/deep (spontaneous) | 3.7 (3.1) | 0.0–9.0 |
| Paroxysmal | 3.3 (2.5) | 0.0–9.0 |
| Evoked | 3.1 (2.5) | 0.0–8.7 |
| Paraesthesia/dysaesthesia | 3.3 (2.6) | 0.0–8.5 |
| NPSI Total | 33.4 (24.2) | 0.0–80.0 |

#### *Group comparisons*

Group differences (DPN − HC) were estimated with Bayesian linear regression (brms[7]; 4 chains, 4,000 iterations, 1,000 warm-up).

**Table S3. Bayesian group comparisons on questionnaire measures (n = 65).**

| Measure | Posterior Mean (DPN - HC) | 95% HDI | P(DPN > HC) |
|---|---|---|---|
| MNSI | 3.85 | [2.80, 4.82] | 1 |
| PHQ-9 | 3.05 | [1.29, 4.87] | 1 |
| STICSA State | 5.50 | [2.55, 8.44] | 1 |
| STICSA Trait | 4.58 | [1.72, 7.51] | 1 |

The DPN group scored higher on all four measures (Table S3).

#### *Associations with DDM parameters*

Questionnaire scores were related to participant-level parameters of the hierarchical drift diffusion model in the main text (posterior means): drift rate at the lowest intensity, boundary separation and non-decision time (seconds, averaged over cold and warm). Predictors and outcomes were z-scored and regressed in brms with $\beta \sim \text{Normal}(0, 0.5)$ (4 chains, 4,000 iterations, 1,000 warm-up). MNSI and NPSI were tested within the DPN group (n = 28); PHQ-9 and STICSA across both groups (n = 65), adjusted for group.

**Table S4. Associations between questionnaire scores and participant-level DDM parameters.** Top: within DPN (n = 28). Bottom: both groups (n = 65), adjusted for group. $\beta$ = standardised coefficient; $P(\beta > 0)$ = posterior probability of a positive effect; $P(|\beta| < 0.1)$ = posterior probability of a negligible effect.

| Predictor | DDM Parameter | N | $\beta$ | 95% HDI | $P(\beta > 0)$ | $P(\lvert\beta\rvert < 0.1)$ |
|---|---|---|---|---|---|---|
| MNSI | Drift Rate | 28 | 0.184 | [-0.19, 0.53] | 0.846 | 0.265 |
| MNSI | Boundary | 28 | 0.267 | [-0.09, 0.62] | 0.929 | 0.154 |
| MNSI | Non-Decision Time | 28 | 0.058 | [-0.32, 0.42] | 0.628 | 0.398 |
| NPSI Total | Drift Rate | 28 | 0.049 | [-0.31, 0.42] | 0.604 | 0.394 |
| NPSI Total | Boundary | 28 | 0.079 | [-0.28, 0.46] | 0.665 | 0.371 |
| NPSI Total | Non-Decision Time | 28 | 0.050 | [-0.31, 0.41] | 0.603 | 0.396 |
| PHQ-9 | Drift Rate | 65 | 0.138 | [-0.12, 0.39] | 0.856 | 0.356 |
| PHQ-9 | Boundary | 65 | -0.090 | [-0.35, 0.17] | 0.247 | 0.460 |
| PHQ-9 | Non-Decision Time | 65 | -0.076 | [-0.34, 0.18] | 0.282 | 0.486 |
| STICSA State | Drift Rate | 65 | 0.059 | [-0.20, 0.31] | 0.675 | 0.512 |
| STICSA State | Boundary | 65 | 0.097 | [-0.16, 0.36] | 0.768 | 0.441 |
| STICSA State | Non-Decision Time | 65 | -0.022 | [-0.28, 0.24] | 0.437 | 0.544 |
| STICSA Trait | Drift Rate | 65 | 0.106 | [-0.15, 0.36] | 0.799 | 0.429 |
| STICSA Trait | Boundary | 65 | 0.074 | [-0.17, 0.34] | 0.722 | 0.490 |
| STICSA Trait | Non-Decision Time | 65 | -0.047 | [-0.31, 0.20] | 0.358 | 0.530 |

No association was credible; all 95% HDIs included zero (Table S4). The largest was between MNSI and boundary separation within DPN ($\beta = 0.27$, 95% HDI $[-0.09, 0.62]$). Depression and anxiety, although higher in DPN, were not related to any DDM parameter.

### S2. Model specifications

**Table S5. Model specifications for spatial summation and lateral inhibition.**

| Model | DV | Parameter | Predictors |
|---|---|---|---|
| Ordered beta regression (ORB) | Ratings | | ~ as*x1*m*group + as*x2*m*group<br>+ ds*x1*m*group + ds*x2*m*group |
| Drift diffusion model (DDM) | RT | v | ~ as*x1*m*group + as*x2*m*group<br>+ ds*x1*m*group + ds*x2*m*group |
| | | a | ~ group |
| | | z | ~ 1 |
| | | t | ~ m*group |
| Shifted lognormal | P-RT | mu | ~ as*x1*m*group + as*x2*m*group<br>+ ds*x1*m*group + ds*x2*m*group |
| | | t | ~ m*group |

*Note.* DV = dependent variable; ORB = Ordered Beta Regression; DDM = Drift Diffusion Model; RT = decision response time (corresponding to the duration of arm contact with the thermode); P-RTs = post-decision response time (corresponding to the time between arm removal from the thermode and motor execution of the binary choice); v = drift rate; t = non-decision time; a = boundary separation, z = starting point bias; as = area size; ds = distance size; x1 = contrast between low and mid intensity; x2 = contrast between mid and high intensity; m = stimulus modality (cold, warm).

**Table S6. Parameterization of the stimulation intensity variable.**

| Intensity level | x1 | x2 |
|---|---|---|
| Low | 0 | 0 |
| Mid | 1 | 0 |
| High | 1 | 1 |

*Note.* x1 = contrast between low and mid intensity; x2 = contrast between mid and high intensity.

### S3. Posterior predictive checks

Data were simulated from each model's posterior: for the drift diffusion model, a choice and a contact time for every trial from 50 posterior draws (random walk with 1-ms steps and the 10-s trial limit); for the ordered beta models, a rating for every trial from 100 draws.

The drift diffusion model reproduced the qualitative pattern of the data: accuracy increased and contact times decreased with intensity, accuracy was lower for cold, and group differences in accuracy had the observed direction (Figure S1). It overestimated accuracy by 1–4 percentage points, underestimated median contact times by 0.1–0.3 s and overestimated the 90th percentile by 0.3–1.0 s, in both groups and all conditions.

The ordered beta models reproduced mean intensity and burning ratings closely (mean absolute error 0.6 and 0.7 points on the 0–100 scale; Figures S2 and S3). The proportion of zero ratings was captured well for intensity ratings (8 of 72 cells outside the 95% predictive interval) and less well for burning ratings (22 of 72 cells).

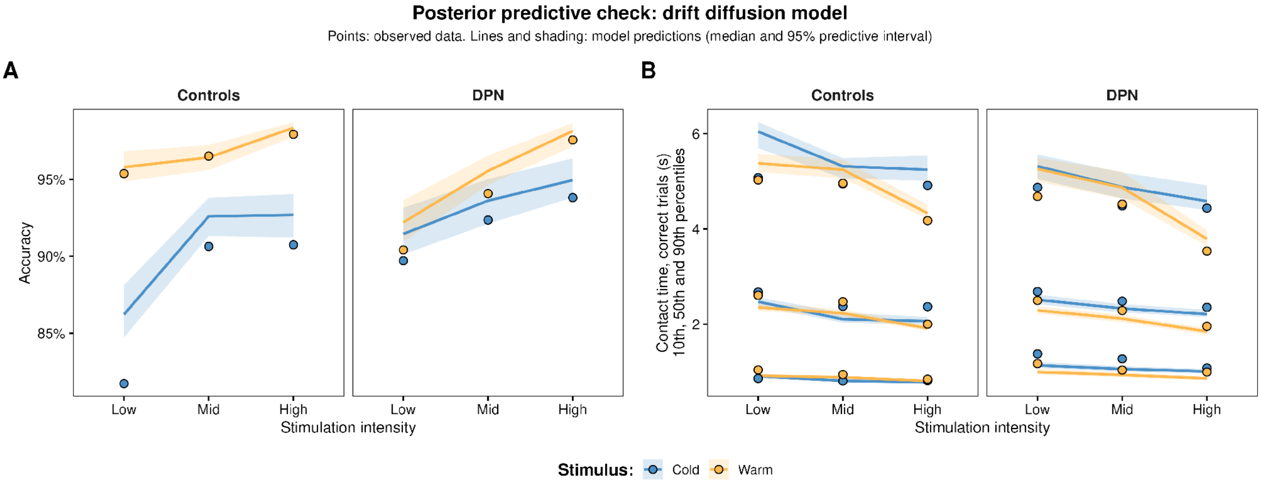



**Figure S1. Posterior predictive check of the drift diffusion model:** (A) accuracy and (B) 10th, 50th and 90th percentiles of contact time on correct trials, by group, modality and intensity. Points: observed data; lines and shading: median and 95% interval of 50 simulations.

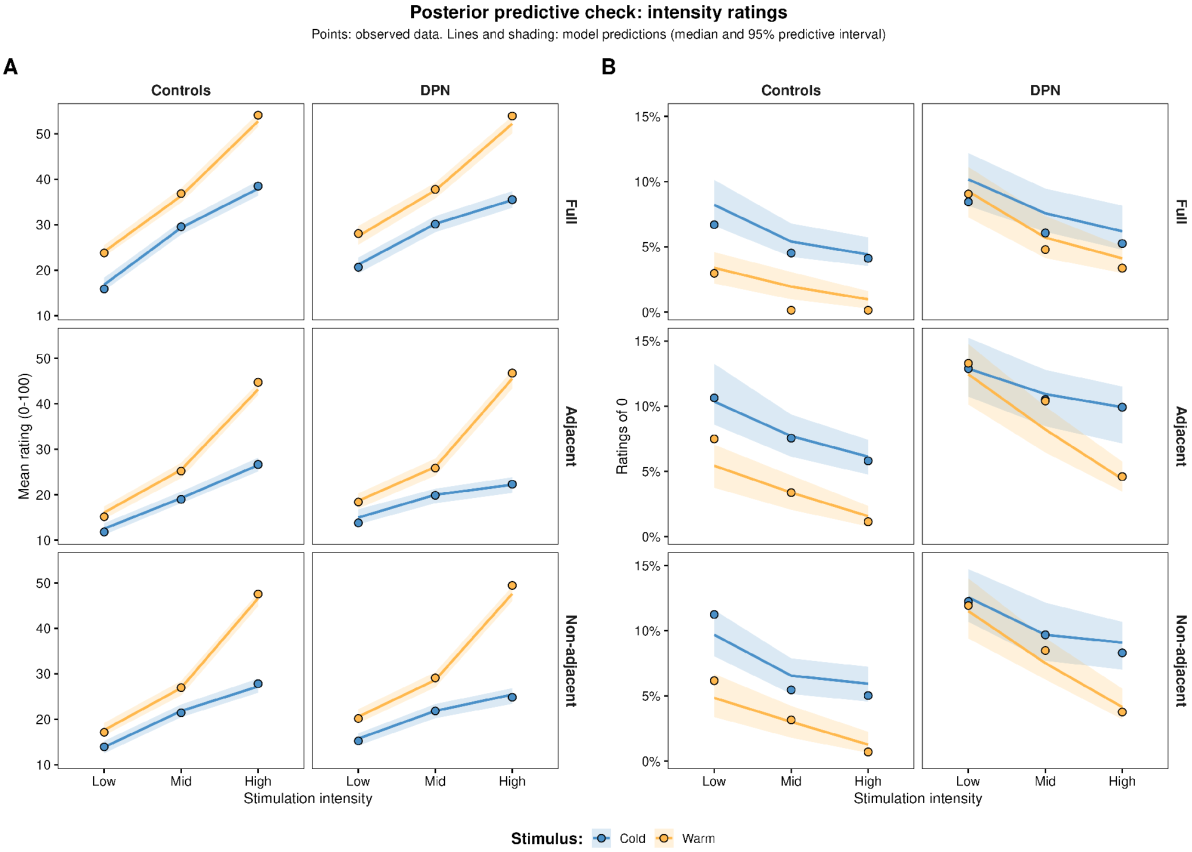



**Figure S2. Posterior predictive check of the ordered beta model of intensity ratings:** (A) mean rating and (B) proportion of zero ratings, by group (columns), configuration (rows), modality and intensity. Points: observed data; lines and shading: median and 95% interval of 100 simulations.

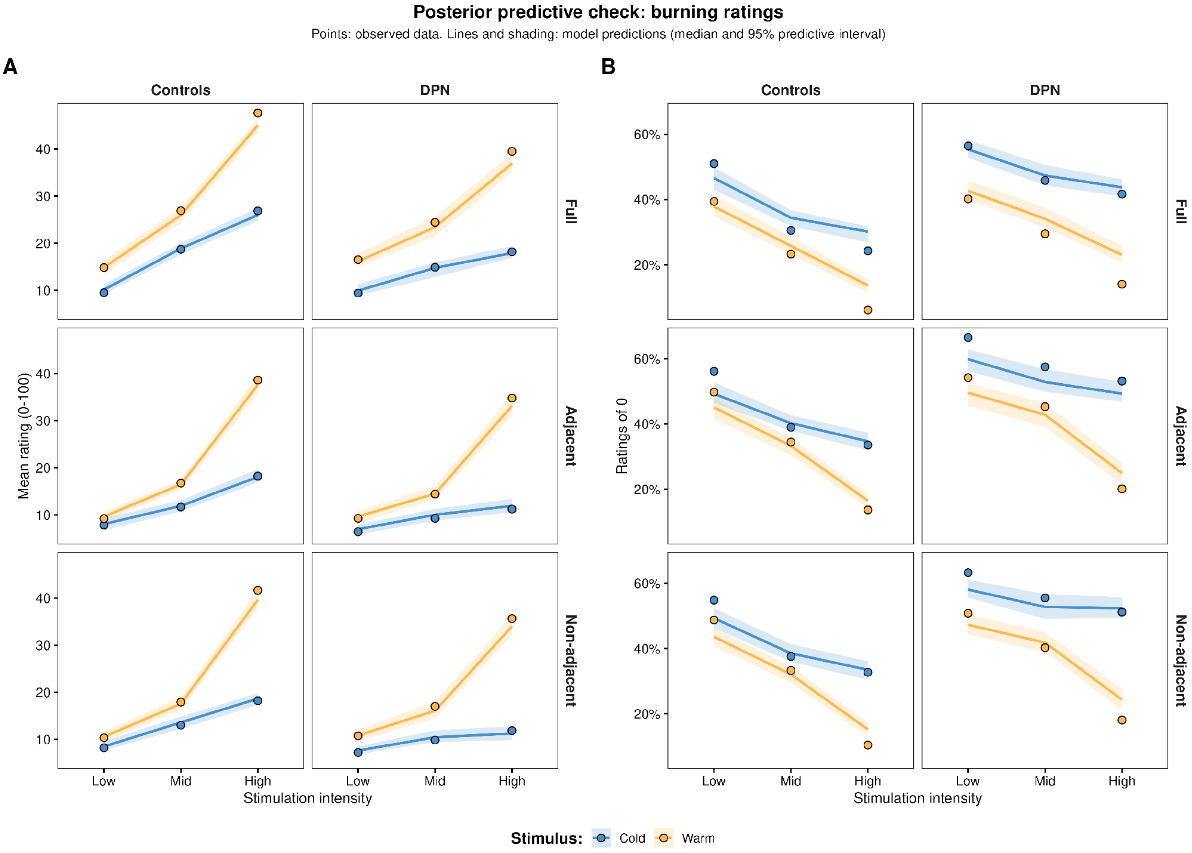



**Figure S3. Posterior predictive check of the ordered beta model of burning ratings, plotted as in Figure S2.**

### S4. Burning ratings and post-decisional response times

Spatial summation and lateral inhibition of burning ratings and post-decisional response times, reported in the main text, are shown in Figures S4 and S5.

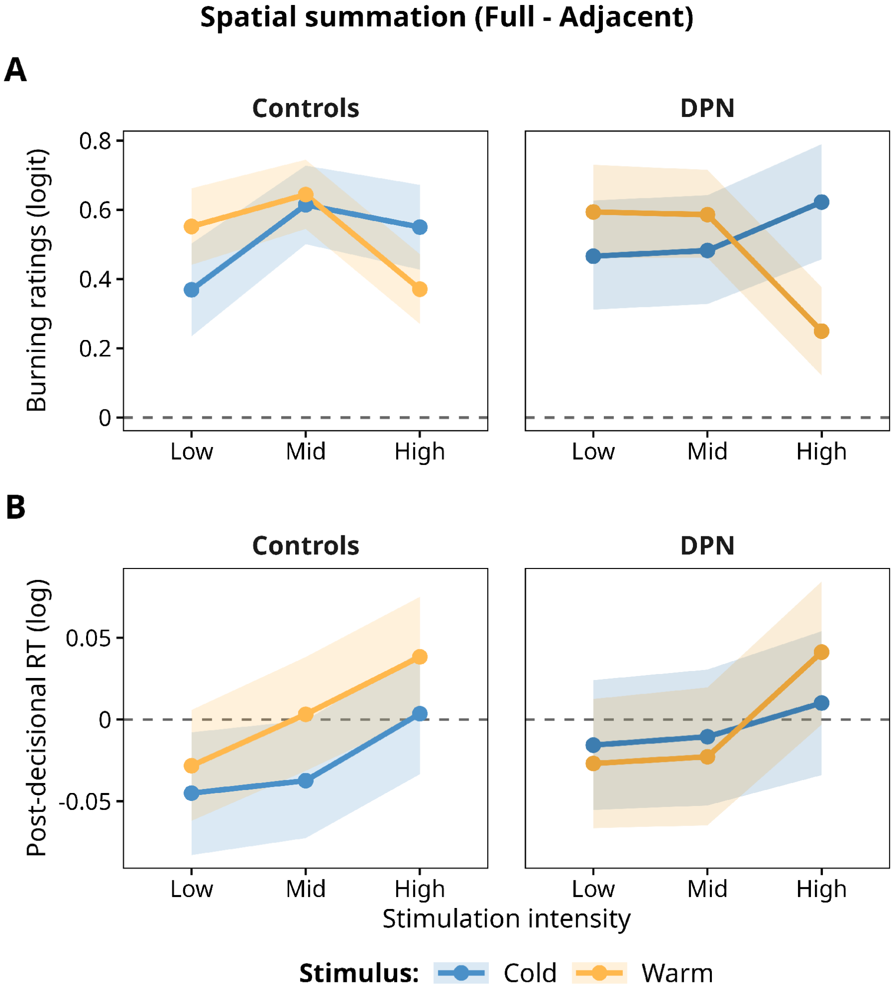


**Figure S4. Spatial summation (Full – Adjacent) of (A) burning ratings (logit scale) and (B) post-decisional response times (log scale) by group, modality (cold blue, warm orange) and intensity.** Ribbons: 90% credible intervals; dashed line: no effect.

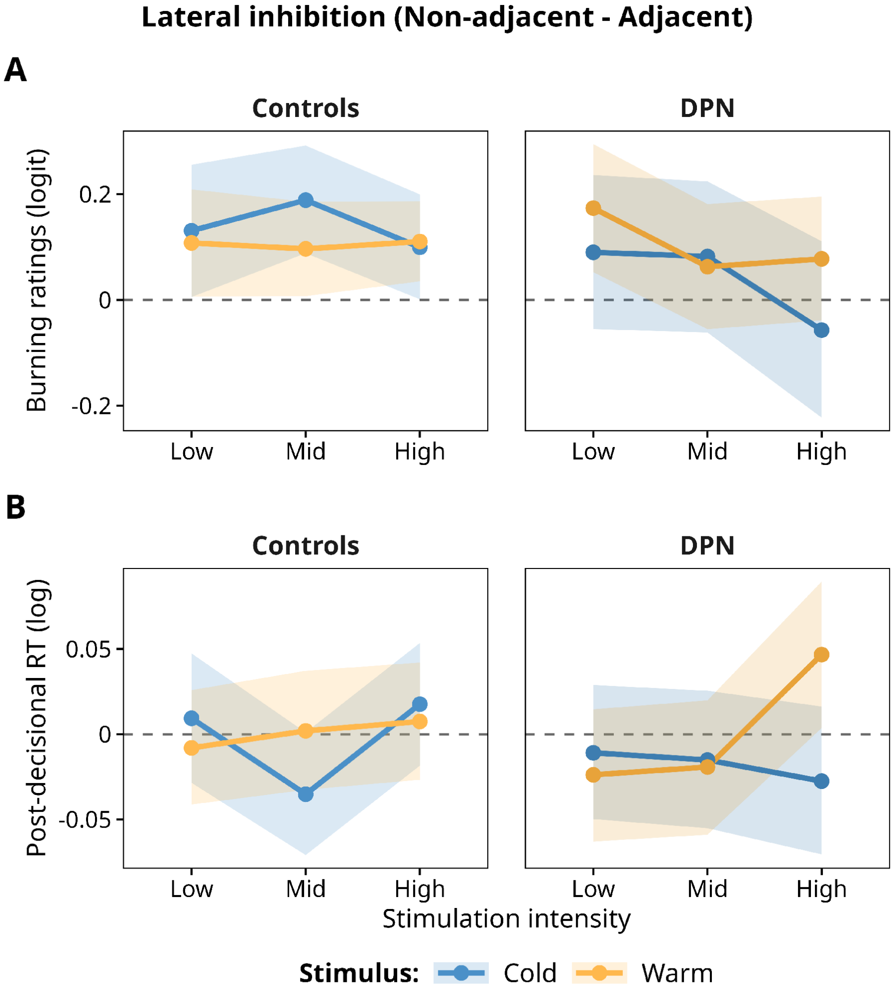



**Figure S5. Lateral inhibition (Non-adjacent − Adjacent) of (A) burning ratings and (B) post-decisional response times, plotted as in Figure S4.**

### S5. Exploratory analyses

#### *Ratings versus drift rates*

To compare group differences in spatial summation (Full − Adjacent) between intensity ratings and drift rates, spatial summation in each condition was expressed relative to each measure's mean across conditions and groups, per posterior draw (draws of the two models paired by index). The measure × group contrast was the DPN − HC difference for ratings minus that for drift rates. The difference between this contrast at low-intensity cold and at high-intensity warm was $-1.05$ (95% HDI $[-1.77, -0.36]$, $p = .002$).

#### *Cold detection and drift spatial summation*

Across all participants ($n = 64$; one control without thresholds), cold detection threshold and slope (log scale, single-participant psychometric fits) were correlated with spatial summation of drift rate for low-intensity cold (participant-level posterior means). For each pair, both measures were z-scored and regressed in brms as in S1. Spatial summation was not related to threshold ($r = -0.10$, 95% HDI $[-0.35, 0.13]$) or slope ($r = 0.10$, 95% HDI $[-0.13, 0.35]$); higher thresholds were associated with shallower slopes ($r = -0.42$, 95% HDI $[-0.64, -0.20]$; Figure S6).

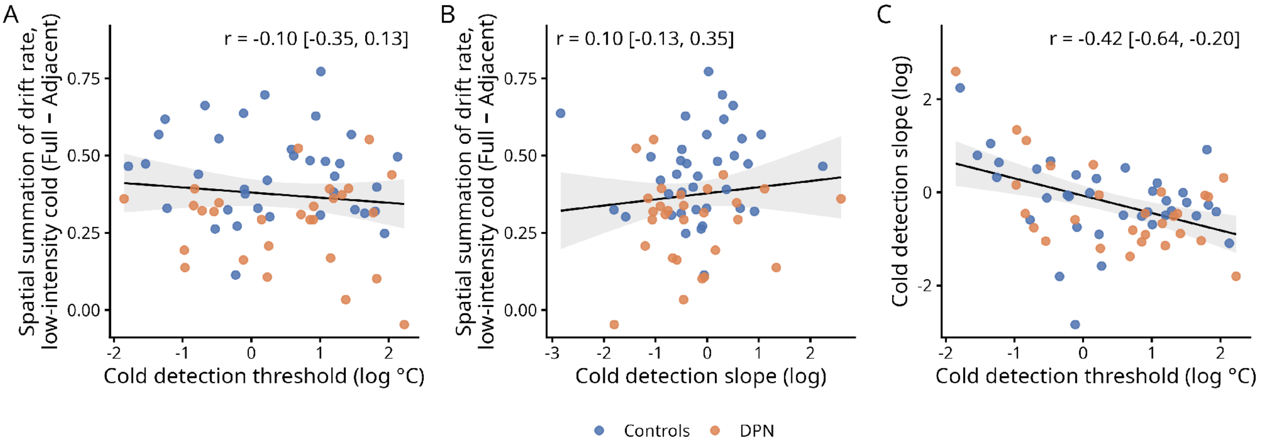


**Figure S6. Cold detection and spatial summation of drift rate for low-intensity cold (n = 64): spatial summation against (A) cold detection threshold and (B) slope, and (C) slope against threshold.** Points: participant-level posterior means (controls blue, DPN orange); line and band: linear fit with 95% confidence band; r with 95% HDI.
